# Evaluating the cost-effectiveness of CarePak, a co-packaging solution for self-monitoring of blood glucose, for people living with diabetes in Tanzania

**DOI:** 10.64898/2026.12.04.26369698

**Authors:** Mercy Mvundura, Siri Wood, Gerald Robi, James Tumaini Kengia, Helen McGuire

## Abstract

People living with type 1 or type 2 diabetes mellitus in low- and middle-income countries have limited access to supplies for self-monitoring of blood glucose. A co-packaging solution called CarePak was developed to provide consistent access to these supplies. We evaluated the cost-effectiveness of CarePak using data from Tanzania. We leveraged health impact models to predict risk reductions for diabetes-related complications from improved glucose levels due to self-monitoring of blood glucose with CarePak versus no CarePak. Data on glucose levels were obtained from a health impact trial conducted as part of the CarePak pilot in Tanzania. The health impact estimates were combined with costing data from the pilot and data from the literature. We evaluated various CarePak pricing, including study procurement prices. The cost-effectiveness analysis was done from a health system perspective, with a one-year time horizon and 2024 as the reference year. We calculated the incremental cost per disability-adjusted life year averted. Sensitivity analyses were done to evaluate the impact of changes in inputs on the model outputs. Cost-effectiveness thresholds were based on increments of the Tanzania per capita gross domestic product in 2024. Our analysis found that among CarePak users with type 1 diabetes mellitus, the incremental cost per disability-adjusted life year averted was US$558, making it cost-effective at study procurement prices. Among those with type 2 diabetes mellitus, the cost per disability-adjusted life year averted was US$5,886, making it not cost-effective. Sensitivity analyses showed that the cost of CarePak had the largest impact on the results. Co-packaging solutions such as CarePak can be a cost-effective solution for people with type 1 diabetes mellitus. This evidence can inform the inclusion of such interventions in health benefit packages.

## 1. Introduction

The World Health Organization estimated that in 2022, approximately 830 million people globally were living with diabetes, with an increasing burden in low- and middle-income countries (LMICs) [1]. The International Diabetes Federation (IDF) estimates that among the 49 IDF Africa Region countries, the United Republic of Tanzania has the second-highest number of adults aged 20 to 79 years with diabetes and the fourth-highest prevalence. In 2024, the number of people with diabetes in Tanzania was estimated at almost 3 million, with an age-standardized prevalence rate of 9.8 per 100 [2]. Among people living with diabetes (PLWD), consistent self-monitoring of blood glucose (SMBG) can provide information for clinical decision-making and self-management, which can help inform decisions about their treatment regimen; lifestyle, including diet and physical activity; medications; and management of glucose levels outside of target range. Making adjustments to lifestyle based on insights from SMBG data and seeking care when needed can help PLWD, particularly insulin users, achieve their glycemic goals and reduce or prevent the risk of acute and chronic diabetes-related complications such as hypo or hyperglycemia, cardiovascular disease, vision impairments, and chronic kidney disease [3], particularly among insulin users [4], [5], [6]. In many LMICs, health systems are poorly equipped to address chronic conditions, and specifically for diabetes, there are challenges with the availability of and access to devices and supplies needed for self-management of diabetes [7], including SMBG. In Tanzania, a recent study found that there was a barrier to access for test strips needed for SMBG [7], and another found that poor glucose control and high levels of complications were common among children with type 1 diabetes mellitus (T1DM) despite a relatively short duration of diagnosis, especially in rural areas [6]. In addition, strips must match the blood glucose monitoring device, and if the correct strip is not available, people are forced to buy a new device or forgo monitoring.

To address barriers to availability of devices and associated testing supplies faced by PLWD and increase the likelihood of SMBG, PATH worked with members of the Coalition for Access to NCD Medicines, PLWD, clinicians, and policymakers to develop a “co-packaging” solution called CarePak and tested it in five countries. The CarePak kit includes a glucometer, test strips, lancets, alcohol swabs, clean needles and syringes for insulin administration, a sharps disposal box for used needles, and an educational booklet and blood glucose tracking log.

There is some evidence on health care spending for diabetes-related care in Tanzania [8], [9], [10], [11] and other countries in the region [9], [11], [12], but there is a dearth of evidence on the cost-effectiveness of diabetes management interventions [13] such as CarePak for SMBG. Most evidence on cost-effectiveness of SMBG interventions is generated in high-income countries; in these high-income countries, the value proposition for SMBG for T1DM is well established, with the most recent economic evaluations showing cost-effectiveness of the more expensive continuous blood glucose monitoring devices compared to SMBG devices [14], [15]. However, the evidence on the value of SMBG for people with T2DM is mixed, with some studies in the USA, UK, and Switzerland finding SMBG to be cost-effective for patients with T2DM [16], [17], [18], while others found it to be cost-effective only with less frequent testing in a Canadian population [19], and others found it not cost-effective for a UK population [20].

As low- and middle-income countries make decisions about which interventions to cover in their health insurance packages and for which populations, evidence on the cost-effectiveness of interventions such as CarePak for SMBG can guide decision-making on benefit packages. A health impact study of CarePak in Tanzania, implemented in 2024–2025, offered the opportunity to conduct this cost-effectiveness study, to explore the value for money of CarePak, the aim of which was to evaluate the cost-effectiveness of the CarePak intervention for SMBG among people with T1DM and T2DM in Tanzania versus no CarePak. Results of the health impact study are reported separately.

## 2. Materials and Methods

### 2.1. Health Data

We leveraged de-identified patient-level health data from a health impact study in Tanzania for our cost-effectiveness analysis. These data were obtained from a randomized controlled trial led by PATH that was conducted at eight health facilities in eight districts across two zones in Tanzania. The trial enrolled 250 participants in the control group and 250 in the intervention group. Forty percent of individuals enrolled in the trial had type 1 diabetes mellitus (T1DM). Those in the intervention arm received the CarePak kit and orientation on its use, including the education booklet and glucose log provided as part of the kit. The CarePak starter kit included a glucometer, and for those on insulin, it included 100 test strips, 100 lancets, 100 alcohol swabs, 30 insulin syringes, a reusable sharps container, a glucose log, and an education booklet. Those not on insulin received a glucometer, 50 test strips, 50 alcohol swabs, 50 lancets, and both the education booklet and the glucose log. Participants in the intervention arm received monthly resupplies of test strips, alcohol swabs, lancets, glucose logs, and syringes (only for those on insulin). Those in the control arm did not receive the intervention but continued to receive the standard of care, and if they were conducting any self-monitoring of blood glucose (SMBG), they self-procured their supplies.

Participants in both the control and intervention groups were followed over a six-month period from July 2024 to February 2025. The study included a medical examination at enrollment, during which HbA1c blood glucose levels were measured by trained health staff, and the measurement was repeated at midline and endline. The baseline medical examination also collected information on participants’ age, weight, and height, and a survey provided demographics such as gender and habits related to SMBG. Participants were also asked about ownership of glucometers and the frequency of SMBG. Of the 500 people enrolled, 462 remained in the study at the end of the six-month trial, of whom 238 were in the control group and 224 in the intervention group. We used data for these participants in the analysis, of whom 175 had T1DM, and 287 had type 2 diabetes mellitus (T2DM), with 86 of the participants with T1DM and 138 of the participants with T2DM in the intervention group. Among individuals in the control group living with T1DM, 49% owned a glucometer and reported conducting SMBG, compared with 30% of participants with T2DM.

### 2.2. Models Leveraged for the Health Impact Analyses

We used two models to predict the impact of changes in blood glucose levels on health outcomes, comparing the control and intervention groups. For those with T1DM, we used the open-source COSMO-T1D [21] model, which is a patient-level probabilistic discrete-time simulation model. Data from the Swedish National Diabetes Register ere used for model development. The model predicts annual probabilities of first and second acute diabetes-related complications (such as coronary vascular events, stroke, amputation, severe hypoglycemia, and severe hyperglycemia) and chronic conditions (such as heart failure, peripheral vascular disease, and end-stage renal disease) over time. Using the online model tool, we entered patient-level information such as age at diabetes disease onset, current smoking status, sex, body mass index, and HbA1c levels of each participant in the control and intervention groups. The model generated annual values of risk factors and indicators for the occurrence of complications for each individual based on the patient-level data we supplied. We aggregated the output for the control group separately from that of the intervention group and compared the aggregated risks for the control and intervention groups.

For those with T2DM, we used the UK-PDS Outcomes model [22], [23], which is a computer simulation model obtained under a user license for estimating the long-term impact of health interventions for people with type 2 diabetes. The model was developed primarily to assess the lifetime benefits of diabetes-related interventions. In particular, the model is intended to facilitate economic evaluations by estimating changes in health outcomes when risk factors such as blood glucose level are modified. The model also estimates the cumulative risk of complications based on participant-specific data such as HbA1c levels, age, weight, height, gender, and ethnicity. The model predicts the risk of diabetes-related complications such as ischemic heart disease, myocardial infarction, heart failure, stroke, amputation, blindness, renal failure, and ulcer at determined time points based on the patient-level data we supplied.

Key model assumptions and demographic characteristics of the modeled cohort are shown in Table 1. Notably, in the health impact trial (unpublished data, unadjusted results), over six months, HbA1c levels decreased from 10.6% (95% CI: 10.2, 11.0) to 9.2% (95% CI: 8.9, 9.5) in the intervention group (n = 224), compared with a change from 10.7% (95% CI: 10.3, 11.1) to 10.5% (95% CI: 10.1, 10.9) in the control group (n = 238). These data and other inputs are presented separately for those with T1DM and those with T2DM.

**Table 1.** Health impact and cost model inputs (costs in 2024 US$)

| **Health impact inputs** | **Value** | **Data source** |
|---|---|---|
| Mean endline HbA1c for those with T1DM in the control group | 11.7% | CarePak trial |
| Mean endline HbA1c for those with T1DM in the intervention group | 10.2% | CarePak trial |
| Mean endline HbA1c for those with T2DM in the control group | 9.1% | CarePak trial |
| Mean endline HbA1c for those with T2DM in the intervention group | 8.3% | CarePak trial |
| Mean age in years for those with T1DM in the control group | 24 | CarePak trial |
| Mean age in years for those with T1DM in the intervention group | 25 | CarePak trial |
| Mean age in years for those with T2DM in the control group | 56 | CarePak trial |
| Mean age in years for those with T2DM in the intervention group | 57 | CarePak trial |
| Mean duration in years of diabetes diagnosis for those with T2DM in the control group | 8 | CarePak trial |
| Mean duration in years of diabetes diagnosis for those with T2DM in the intervention group | 7 | CarePak trial |
| Mean body mass index for those with T1DM in the control group | 21 | CarePak trial |
| Mean body mass index for those with T1DM in the intervention group | 22 | CarePak trial |
| Mean body mass index for those with T2DM in the control group | 26.6 | CarePak trial |
| Mean body mass index for those with T2DM in the intervention group | 28.0 | CarePak trial |
| Proportion of the control group with T1DM who own a glucometer | 49% | CarePak trial |
| Proportion of the control group with T2DM who own a glucometer | 30% | CarePak trial |
| Cost inputs | Cost (US\$) | Data source |
| CarePak annual cost for T1DM (base case) | 249 | CarePak trial |
| CarePak annual cost for T1DM (NMS pricing for two different brands) | 192; 139 | CarePak trial |
| CarePak annual cost for T2DM (base case) | 112 | CarePak trial |
| CarePak annual cost for T2DM (Tanzania National Medical Store pricing for two different brands) | 89; 64 | CarePak trial |
| Annual cost for routine care for T1DM | 182 | CarePak trial |
| Annual cost for routine care for T2DM | 48 | CarePak trial |
| Cost for treating a chronic heart condition (first year of occurrence) | 5,960 | [24] |
| Cost for treating stroke (first year of occurrence) | 560 | [25] |
| Annual cost for management of stroke (subsequent years) | 124 | [25] |
| Cost for treating cardiovascular disease (first year of occurrence) | 385 | [25] |
| Annual cost for management of cardiovascular disease (subsequent years) | 308 | [25] |
| Dialysis (per session) | 166 | [24] |
| Cost for an amputation | 2,381 | [26] |

### 2.3. Costing

Data on CarePak kit costs were obtained from project records, based on the CarePak trial. We considered the kit procurement costs for the study (at low-volume procurement levels) and also evaluated how costs would vary if larger volumes of supplies were procured from the Tanzania National Medical Store, the source of all government-procured supplies. For those in the control group who reported practicing SMBG, we assumed testing once per day, as the modal frequencies reported in the survey were once per day and more than once per day. We priced their supplies for SMBG, assuming self-procurement, as informed by study data. Survey data from participants in the trial provided information on costs for routine diabetes-related care. Costs for treatment of complications were obtained from the literature [8], [24], [25], [26]. Costs are reported in 2024 US$, and where data from the literature were from prior years, we inflated these estimates to 2024 US$. An exchange rate of 2,688 TZS per US$ was used, which was the mid-year exchange rate in 2024. The costing data used in the analysis are shown in Table 1.

### 2.4. Cost-Effectiveness Analysis

The cost-effectiveness modeling was done from a health system perspective. The analysis was done in Microsoft Excel, where we combined the costing data with the health impact estimates generated from the two models described above to evaluate the incremental cost-effectiveness ratios (ICERs) of CarePak versus no CarePak for a hypothetical cohort of 1,000 people living with diabetes (PLWD), scaling the data from the cohort included in the trial as described above. We used the Institute of Health Metrics and Evaluation [27] data to estimate disability-adjusted life years (DALYs) for each of the diabetes-related complications outputted in the health impact models we leveraged. Given that the client-level data were collected for a six-month period during the trial, we used a one-year time horizon for the analysis, which was the shortest time horizon possible for the outputs generated from the health impact models leveraged for the analysis. No discounting was done when the time horizon for the analysis was one year. We used the per capita gross domestic product (GDP) as the willingness-to-pay (WTP) threshold, as the country does not have any defined WTP thresholds. We evaluated the ICERs at various WTP thresholds, including 0.5, 1, and 3 times the per capita GDP. The per capita GDP for Tanzania in 2024 was US$1,186, according to World Bank data [28].

### 2.5. Scenario and Sensitivity Analyses

We conducted a scenario analysis to evaluate the impact on the ICER of lowering the price of CarePak, using the large-volume procurement prices from the National Medical Store shown in Table 1. In addition, we evaluated the impact on the ICERs of applying the lower and upper values of the event rates for diabetes-related complications. We also conducted a probabilistic sensitivity analysis using @Risk software (Lumivero, Denver, Colorado, USA) to identify the impact of varying cost inputs on the ICERs. Probabilistic sensitivity analyses are multivariate sensitivity analyses using simulation methods in which probability distributions are assigned to key model inputs to evaluate the impact of changing parameter values simultaneously on ICER estimates. We assumed cost inputs followed a gamma distribution to account for the skewness of costs. The simulation chose the set of key input values by randomly sampling from each distribution, and we ran the model 25,000 times to evaluate the robustness of the ICER estimates.

### 2.6. Ethical statement

The study was approved by the Tanzania National Institute for Medical Research (NIMR) on May 21, 2024, with approval number NIMR/HQ/R.8a/Vol.IX/4627.

## 3. Results

### 3.1. Health Impact Estimates for CarePak versus No CarePak

Table 2 shows that using the characteristics of the clients included in the trial, the reduction in HbA1c due to self-monitoring of blood glucose (SMBG) with supplies in CarePak is modeled to cause a lower cumulative risk of diabetes-related complications for those with type 1 diabetes mellitus (T1DM) and type 2 diabetes mellitus (T2DM), compared to the group not using CarePak. As expected, the health impact of CarePak is larger for those with T1DM than for those with T2DM.

**Table 2.** Modeled cumulative incidence of selected diabetes-related complications for the control and intervention groups over a one-year period.

|  | **Cumulative incidence rates in the control group** | **Cumulative incidence rates in the intervention group** |
|---|---|---|
| **T1DM cohort** |  |  |
| Myocardial infarction | 0.433% | 0.368% |
| Stroke | 0.245% | 0.216% |
| Amputation | 0.278% | 0.246% |
| Hypoglycemia | 3.148% | 2.907% |
| Hyperglycemia | 15.101% | 11.826% |
| **T2DM cohort** |  |  |
| Myocardial infarction | 0.269% | 0.249% |
| Stroke | 0.355% | 0.327% |
| Amputation | 0.129% | 0.084% |
| Blindness | 0.345% | 0.343% |
| Ulcers | 0.136% | 0.120% |

### 3.2. Cost-Effectiveness of CarePak for People With T1DM

Table 3 shows the estimated costs, health impact as measured by disability-adjusted life years (DALYs), and incremental cost-effectiveness ratio (ICER) of CarePak versus no CarePak for those with T1DM. We estimated that for a cohort of 1,000 in the intervention group, procurement of CarePak at study procurement prices would cost approximately US$250,000 annually. Total costs for self-procurement of unbundled test supplies for those in the control group were approximately US$46,000, as not all were self-monitoring and not all were doing so consistently. The reductions in diabetes-related complications due to improved HbA1c levels from SMBG with CarePak were estimated to reduce costs of care for diabetes and related complications by approximately US$42,000, compared with no CarePak, for a cohort of 1,000 people in each group. However, these savings do not outweigh the CarePak procurement costs, and so CarePak results in an incremental cost to the health system of approximately US$162,000 over a one-year period. We estimated that 290 DALYs were averted with CarePak, and the ICER is estimated at US$588 per DALY averted. The estimated ICER is below 0.5 ×per capita gross domestic product (GDP) for Tanzania, and so CarePak would be considered a highly cost-effective intervention for those with T1DM.

**Table 3.** Health impact, cost in 2024 US$, and incremental cost-effectiveness ratio for the T1DM cohort of 1,000 people over a one-year horizon.

|  | **Intervention group** | **Control group** | **Difference (intervention vs control)** |
|---|---|---|---|
| Costs of SMBG | US\$249,300 | US\$45,906 | US\$203,394 |
| Costs routine care and treatment of complications | US\$546,485 | US\$588,189 | −US\$41,704 |
| Total costs | US\$795,785 | US\$634,094 | US\$161,691 |
| Disability adjusted life years lost (DALYs) | 1,534 | 1,824 | −290 |
| Incremental cost per DALY averted |  |  | US\$558 per DALY averted |

Tanzania's per capita GDP for 2024 was US\$1,186. Therefore, 0.5 × the per capita GDP was US\$593, while 3 × the per capita GDP was US\$3,558.

### 3.3. Cost-Effectiveness of CarePak for People With T2DM

Table 4 shows the cost-effectiveness estimates for those with T2DM. We estimated that for this cohort, procurement of CarePak was approximately US$112,000. The reduction in costs for care from diabetes-related complications due to better SMBG with CarePak was approximately US$13,000. The incremental costs to the health system with CarePak were estimated to be approximately US$85,000 for this cohort over a one-year period. The incremental cost-effectiveness ratio was estimated at US$5,886 per DALY averted, which was more than three times the per capita GDP for Tanzania. At the study procurement prices and with this health impact, CarePak was not considered a cost-effective intervention for those with T2DM.

**Table 4.** Health impact, cost in 2024 US$, and incremental cost-effectiveness ratio for the T2DM cohort of 1,000 people over a one-year horizon.

|  | **Intervention group** | **Control group** | **Difference (intervention vs control)** |
|---|---|---|---|
| Costs of SMBG | US\$112,310 | US\$14,319 | US\$97,991 |
| Costs of routine care and treatment of complications | US\$130,862 | US\$144,350 | −US\$13,488 |
| Total costs | US\$243,172 | US\$158,669 | US\$84,503 |
| Disability adjusted life years lost (DALYs) | 553 | 568 | -14 |
| Incremental cost per DALY averted |  |  | US\$5,886 per DALY averted |

Tanzania's per capita GDP for 2024 was US\$1,186. Therefore, 0.5 × the per capita GDP was US\$593, while 3 × the per capita GDP was \$3,558.

### 3.4 Sensitivity Analyses

#### 3.4.1 Impact Pricing of CarePak

Using lower CarePak pricing which may come with larger-volume procurement costs improved the cost-effectiveness estimates. For the cohort with T1DM, when assuming CarePak pricing of US$192 per kit per year, the ICER was US$360 per DALY averted, while at a price of US$139 per kit, the ICER was US$177 per DALY averted, making CarePak even more cost-effective for those with T1DM.

For those with T2DM, when the CarePak price was US$89, the ICER was US$4,262 per DALY averted, which was still above the willingness-to-pay threshold of three times the per capita GDP. If the price was US$64, the ICER was US$2,521 per DALY averted, which was between two and three times the per capita GDP. CarePak pricing would need to be below US$35 per year per kit for it to be considered cost-effective for those with T2DM at a willingness-to-pay threshold of 0.5 times the per capita GDP.

#### 3.4.1 Impact of Varying Event Rates for Diabetes-Related Complications

As expected, assuming reduced event rates of diabetes-related complications made CarePak less cost-effective, and increasing the event rates made it more cost-effective. However, within the event rate ranges provided by the models used for the impact analyses, the decision on whether CarePak was cost-effective did not change as we varied these inputs. For example, for those with T1DM, when low values of the event rates were used for all diabetes-related complications, the ICER was US$705 per DALY averted, and when the upper end of the event rates was assumed, the ICER was US$455.

### 3.4.2 Probabilistic Sensitivity Analysis for Cost Inputs

The probabilistic sensitivity analysis (Figures 1 and 2) shows that among the cost inputs, the cost of CarePak had the largest impact on the ICER estimates for both those with T1DM and those with T2DM. As Figure 1 shows, even when varying all the cost inputs, the ICERs for the use of CarePak for those with T1DM remained below the 1× per capita GDP threshold, showing it remained highly cost-effective.

**Figure 1.**
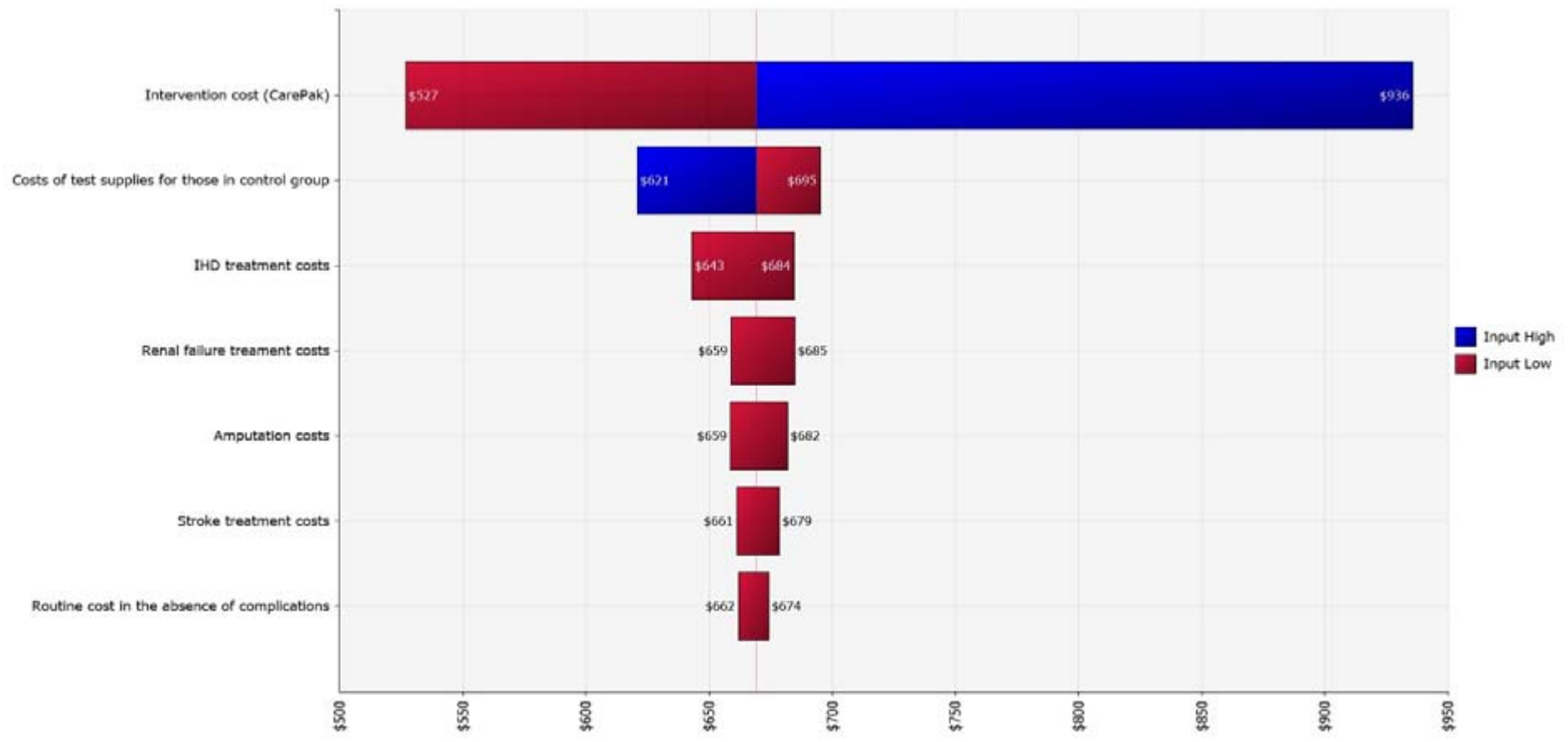
Probabilistic sensitivity analysis for those with T1DM

**Figure 2.**
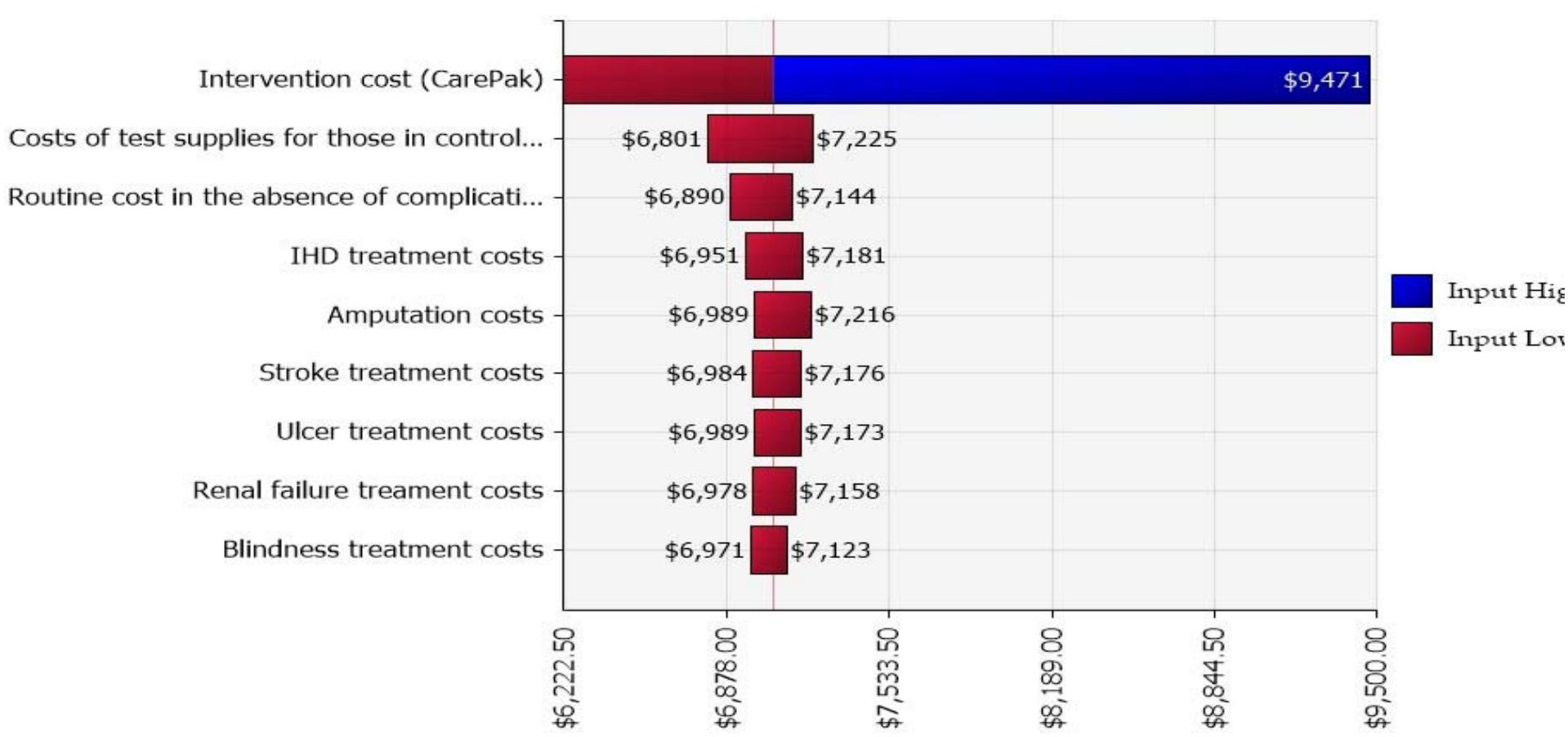
Probabilistic sensitivity analysis for those with T2DM

## 4. Discussion

This analysis evaluated the cost-effectiveness of a co-packaging solution to provide access for people living with diabetes (PLWD) to supplies needed for self-monitoring of blood glucose (SMBG), using data from a randomized, controlled trial in Tanzania. We found that CarePak was a highly cost-effective intervention for those with type 1 diabetes mellitus (T1DM), even at the relatively high procurement prices, based on low volumes procured under study settings, as the estimated health impact from lower HbA1c and risk reduction in diabetes-related complications was larger for this group. However, for those with type 2 diabetes mellitus (T2DM), CarePak was not cost-effective at the study procurement prices and with the current volume of strips provided, as the benefits of SMBG are relatively lower for this population.

Our sensitivity analyses showed that the price of CarePak was a key driver of the cost-effectiveness findings and that price reductions for CarePak could improve the cost-effectiveness of the intervention. For those with T1DM, CarePak was found to be cost-effective (with an incremental cost-effectiveness ratio [ICER] less than 0.5 times the per capita gross domestic product [GDP]), even at the study procurement prices, and it remained below this willingness-to-pay threshold even when varying the CarePak price and all other cost inputs, as done in the probabilistic sensitivity analysis. For those with T2DM, CarePak was not cost-effective at study procurement prices, and lower CarePak prices could bring it within the willingness-to-pay threshold of two times the per capita GDP. The price of CarePak would need to be further reduced for the ICER to be below the threshold of one times the per capita GDP. There are several mechanisms for reducing the cost of the kit, including supply-side mechanisms such as larger-volume procurement and demand-side mechanisms such as reducing the number of supplies in the kit so that users have less frequent testing, as considered in other evaluations [19]. However, for the latter, more studies are needed to evaluate whether the benefits of SMBG through HbA1c reductions are maintained with reduced frequency of testing among those with T2DM.

No previous studies have evaluated the cost-effectiveness of SMBG for low- and middle-income countries (LMICs). However, studies in high-income settings have evaluated this intervention. In high-income countries, there is strong evidence of the benefits of SMBG for those with T1DM, and studies have evaluated more expensive interventions, such as the use of continuous monitoring of blood glucose devices, and found these are more cost-effective than SMBG devices [14], [15]. Studies that have evaluated SMBG for those with T2DM have found mixed results on its cost-effectiveness [16], [17], [18], [19], [20] and have noted similarly lower health impact for this population, with the conclusion that it is sometimes not cost-effective.

This study has several limitations. First, due to the lack of health impact models built on Africa-based data characterizing disease progression and risk of diabetes-related complications, we relied on models built on data from high-income countries. In the future, as data from Africa-based trials following PLWD over long-term periods become available, the findings on cost-effectiveness of interventions can be strengthened by the use of models informed by local data. Second, due to the short duration of our health impact trial on HbA1c levels, we evaluated a one-year time horizon, which is a relatively short period for chronic conditions. However, even with this short horizon, we estimate that CarePak is a cost-effective intervention for those with T1DM. The analysis horizon can be expanded to a longer period, but would require data on long-term adherence to SMBG, which would influence the sustained difference in HbA1c between the control and intervention groups beyond one year. Assuming continued adherence to SMBG over longer periods, we expect that the cost-effectiveness of SMBG would be further improved by this longer time horizon. This is a topic that merits evaluation in further research. Our analysis does not include the societal perspective (which would account for productivity and direct non-medical costs for PLWD when seeking diabetes-related care) due to a lack of data on the productivity impacts of diabetes-related complications on the modeled population. This would be a focus of future research. We also did not model some qualitative benefits of a co-packed solution, such as CarePak, and the benefits of education and time savings when looking for testing supplies, some of which would have been captured if we had evaluated this from a societal perspective.

## 5. Conclusions

Our study evaluated the cost-effectiveness of CarePak, a co-packing solution to provide people living with diabetes (PLWD) with supplies needed for self-monitoring of blood glucose (SMBG). We found that even with a short time horizon of one year and relatively high procurement prices in the study setting, CarePak could be a cost-effective solution for those with type 1 diabetes mellitus (T1DM) due to improved HbA1c levels and results and decreased risk of diabetes-related complications compared to those not using CarePak. However, our evaluation shows that unless there are large decreases in the price of CarePak through high-volume procurement or a reduction in supplies in the kit, it may not be a cost-effective solution for those with type 2 diabetes mellitus (T2DM). The evidence we present may be used for decision-making by noncommunicable disease program managers and insurers as they make decisions about interventions to include in their health benefit packages.

## Data Availability

All data produced in the present work are contained in the manuscript

## Acknowledgement

This research was funded by Roche Diagnostics International, through a grant to PATH. The funders were not involved in the research.

## Authors’ Contributions

MM: Conceptualization, Methodology, Formal Analysis (100%), Writing – original draft preparation (100%), finalization (100%).

SW: Conceptualization, Resources, Validation, Reviewing and editing.

GR: Conceptualization, Validation, Reviewing and editing.

JKT: Conceptualization, Validation, Reviewing and editing.

HM: Conceptualization, Resources, Validation, Reviewing and editing. All authors read and approved the final manuscript.

